# Twenty-first century trends and patterns of self-injury mortality and homicide in the United States

**DOI:** 10.64898/2026.12.14.26370261

**Authors:** Ian R H Rockett, Mark Olfson, Aniruddha Banerjee, Eric D Caine, Ted R Miller, Hilary S Connery, Steven Stack, Kurt B Nolte, Julie Phillips, Haomiao Jia

## Abstract

**Background:** Suicide and drug overdose deaths have increased in the United States, while homicide has fluctuated. We examined changes in the magnitude and composition of combined self-injury and homicide mortality.

**Methods:** This serial cross-sectional study used national death certificate data for the 50 states and the District of Columbia. Self-injury mortality comprised suicide plus 80% of unintentional and 90% of undetermined-intent drug poisoning deaths; homicide excluded terrorism. National trends in crude rates (2000–2024) were assessed with Mann-Kendall tests and joinpoint regression. We compared state and regional rates, percentage changes and the self-injury share of combined mortality between 1999–2001 and 2022–2024.

**Results:** Combined self-injury and homicide mortality more than doubled, from 20.9 to 43.9 per 100 000 (average annual percentage change 2.7%; 95% confidence interval 2.4% to 3.1%). Self-injury mortality drove this rise (3.5% annually; 95% confidence interval 3.2% to 3.9%), accelerating to 10.8% annually in 2018–2021, whereas homicide showed no net change after a transient pandemic-era surge. Combined rates rose in every state and region, most steeply in New England and the Great Lakes; state increases ranged from 56.7% (Nebraska) to 228.0% (Maine). The self-injury share rose nationally from 71.1% to 84.7%, and in every state except South Dakota. The Southeast retained the largest homicide share (18.3%). Findings were robust to smaller attribution weights.

**Conclusions:** Combined self-injury and homicide mortality increased substantially over 25 years, driven predominantly by suicide and drug poisoning. These findings support integrating suicide and overdose prevention while tailoring homicide prevention to regional patterns.

**WHAT IS ALREADY KNOWN ON THIS TOPIC:**

□ Suicide and drug-overdose deaths have risen in the USA, but official suicide counts omit self-injurious drug-poisoning deaths classified as unintentional or undetermined, and self-directed and other-directed fatal injury are rarely examined together.

**WHAT THIS STUDY ADDS:**

□ Between 1999–2001 and 2022–2024, combined self-injury and homicide mortality more than doubled, rising in every state and region, while homicide showed no net long-term change.
□ Self-injury mortality drove the increase, and its share of the combined burden rose from 71.1% to 84.7%.

**HOW THIS STUDY MIGHT AFFECT RESEARCH, PRACTICE OR POLICY:**

□ Suicide and overdose prevention should be integrated nationally, with homicide prevention tailored regionally; a death-certificate self-injury indicator and linked data systems would strengthen surveillance.

## Background

For purposes of death certification by medical examiners and coroners, the Centers for Disease Control and Prevention (CDC) defines a suicide as a death that “results from an intentional self-inflicted [directed] act committed to do self-harm or cause the death of one’s self.”^1^ However, establishing intent after death can be difficult, particularly in drug poisonings.^2^ Litman and colleagues demonstrated more than 60 years ago that psychological autopsies could identify suicide deaths among drug overdoses and other deaths of uncertain intent.^3,4^ Despite this potential, psychological autopsies have not become routine in medicolegal death investigations,^5^ and determining whether a fatal poisoning was intentional rather than unintentional or of undetermined intent remains challenging, because relevant evidence is frequently incomplete or unavailable after death.^6^

Official suicide statistics capture deaths classified as suicide but exclude poisoning deaths classified as unintentional or undetermined. The circumstances surrounding a fatal poisoning may not establish whether drug use was intended to cause death, complicating the distinction between suicidal behaviour, other forms of self-injury, and unintentional poisoning.^7,8^ Therefore, suicide mortality may underestimate the population-level burden of fatal self-injury, particularly when lethal drug poisonings cannot be reliably classified by intent.^9^

One approach to addressing this limitation is to supplement registered suicides with a population-level estimate of self-injurious deaths among lethal drug poisonings. Self-injury mortality (SIM) broadens the measurement of self-directed deaths beyond registered suicides by applying attribution weights to a proportion of drug-poisoning deaths classified as unintentional or undetermined, rather than treating manner of death as a definitive indicator of whether a poisoning was self-directed.^10^

SIM is not intended to reclassify individual deaths as suicide or infer suicidal intent at the individual level. Instead, it provides a complementary surveillance measure of fatal self-injury that may capture part of the burden not represented in conventional manner-of-death classifications. This distinction is important given the scale of lethal drug poisoning and potential overlap between substance misuse, self-injury, and suicidal behaviour.^11^

In this study, we examined trends in SIM, homicide, and their combined mortality in the United States from 2000 through 2024, using these outcomes as measures of self-directed injury mortality, other-directed injury mortality, and their combination, respectively. By examining SIM together with homicide, we sought to characterise changes in their combined burden and relative contributions during the first quarter of the 21st century and identify geographic patterns that could inform suicide, overdose, and homicide prevention.

## Methods

This serial, cross-sectional study is a secondary analysis of aggregated data from a publicly accessible mortality data set. It was exempt from review under the Common Rule (45 CFR 46) because it did not use personally identifiable data.

### Data source and conceptual measurement

We characterised combined self-injury and homicide mortality using 2 complementary analyses: a national temporal analysis of annual trends from 2000 to 2024, and a geographic analysis of state- and Bureau of Economic Analysis (BEA) regional mortality across 2 pooled 3-year periods, 1999–2001 and 2022–2024. Data were obtained from CDC WONDER Underlying Cause of Death files (1999–2020 and 2018–2024 Single-Race files).^12^ All rates are crude deaths per 100 000 population. To stabilise estimates, we calculated period rates as pooled deaths divided by pooled population across the 3-year period, yielding an average annual crude rate.

We examined 3 cause groups in both analyses: SIM, homicide, and total. SIM was operationalised as suicide (X60-X84, Y87.0; all ages) plus population attribution weights applied to unintentional and undetermined drug-poisoning deaths. Specifically, weights of 0.80 were applied for unintentional and 0.90 for undetermined drug poisoning deaths (X40-X45 and Y10-Y15; ages ≥15).^13^ These prespecified weights are population-level parameters and should not be interpreted as estimates of suicidal intent in individual decedents. Homicide was operationalised as assault (X85-Y09, Y87.1; all ages), and terrorism was excluded (U01-U03).

### Statistical analysis

For the national temporal analysis, we assessed monotonic trends in each annual rate series using Mann-Kendall tests. Kendall’s tau summarised trend direction and strength, and the Theil-Sen slope with 95% CI quantified the magnitude of change.^14^ We then fitted joinpoint regression,^15^ a continuous piecewise log-linear model of mortality rate by calendar year, to identify changes (joinpoints) in temporal trends. Each segment was characterised by constant annual percentage change (APC = 100 × [exp(β) − 1]). We fitted models using grid search, restricted candidate joinpoints to observed years, required at least 4 observations per segment, and allowed up to 4 joinpoints; we selected the best fit using the Bayesian Information Criterion. We report segment-specific APCs and the average annual percentage change (AAPC)^16^ over 2000–2024, with 95% CIs.

We assessed covariation between annual SIM and homicide rates using Pearson correlations of the 2 annual rate series, at levels and in year-over-year changes (first differences), for the full period and for the pre-pandemic years 2000–2019, with 95% CIs using the Fisher z-transformation.

We prespecified 3 contemporaneous events as reference points for interpreting joinpoints, rather than as model covariates: the Great Recession (December 2007-June 2009), the emergence of illicitly manufactured fentanyl (approximately 2013), and the COVID-19 pandemic (January 2020–May 2023, the period of the federal public health emergency). Sensitivity analyses repeated the trend and geographic analyses with attribution weights of 0.70/0.80 and 0.60/0.70 for unintentional and undetermined drug poisoning, respectively.

For the 50 states and the District of Columbia, we mapped annual-averaged combined self-injury and homicide mortality rates in each pooled period, percentage changes in rates between periods, the proportion of combined mortality attributable to SIM in each period, and the changes in that proportion. States were grouped into 8 BEA regions: New England, Mideast, Great Lakes, Plains, Southeast, Southwest, Rocky Mountain, and Far West. Regional estimates were calculated as pooled deaths divided by pooled population. Choropleth maps displayed state-level estimates using fixed class intervals shared across the 2 periods to facilitate comparison.

CDC WONDER suppresses subnational cells with 1-9 deaths. For suppressed cells, we assigned 1 death, the minimum count consistent with suppression. This assignment raised each affected state’s SIM rate by no more than 0.06 per 100 000. National estimates summed state counts excluding suppressed cells, lowering national rates by up to 0.03 per 100 000. Analyses used Claude-assisted Python code (NumPy, SciPy, GeoPandas).

This study adhered to the Strengthening the Reporting of Observational Studies in Epidemiology (STROBE) guideline (online supplemental table 3).

### Patient and public involvement

Patients and the public were not involved in the design, conduct, reporting or dissemination of this research.

### Ethics

This study used publicly available, aggregated, de-identified mortality data and was exempt from review under the Common Rule (45 CFR 46). No individual can be identified from these data.

## Results

### National temporal trends

Table 1 and figure 1 summarise national temporal trends from 2000 to 2024. Joinpoint regression identified changes in mortality trajectories near the prespecified historical reference events.

**Table 1.** Trends in crude mortality rates for selected injury causes, United States, 2000–2024^a^.

| **Cause** | **Crude rate per 100 000** |  | **Overall monotonic trend<sup>b</sup>** |  |  | **Joinpoint regression<sup>c</sup>** |  |  |
|  | **2000** | **2024** | **Kendall’s Tau** | ***P* value** | **T-S slope (95% CI)** | **Trend period** | **APC, % (95% CI)** | **AAPC, % (95% CI)** |
|---|---|---|---|---|---|---|---|---|
| Self-injury mortality (SIM) | 14.6 | 32.4 | 0.95 | <0.001 | 0.90 (0.75 to 1.09) | 2000–2018 | 3.9 (3.5 to 4.3)<sup>d</sup> | 3.5 (3.2 to 3.9)<sup>d</sup> |
|  |  |  |  |  |  | 2018–2021 | 10.8 (8.0 to 13.6)<sup>d</sup> |  |
|  |  |  |  |  |  | 2021–2024 | −5.3 (−8.5 to −1.9)<sup>d</sup> |  |
| Homicide | 6.0 | 5.9 | 0.03 | 0.87 | 0.003 (−0.02 to 0.06) | 2000–2007 | 0.2 (−1.0 to 1.4) | 0.0 (−0.3 to 0.4) |
|  |  |  |  |  |  | 2007–2011 | −4.6 (−6.4 to −2.8)<sup>d</sup> |  |
|  |  |  |  |  |  | 2011–2018 | 1.9 (0.8 to 3.1)<sup>d</sup> |  |
|  |  |  |  |  |  | 2018–2021 | 11.2 (8.0 to 14.4)<sup>d</sup> |  |
|  |  |  |  |  |  | 2021–2024 | −8.7 (−11.8 to −5.4)<sup>d</sup> |  |
| Total SIM/homicide | 20.6 | 38.3 | 0.93 | <0.001 | 0.89 (0.74 to 1.14) | 2000–2014 | 2.4 (1.9 to 2.8)<sup>d</sup> | 2.7 (2.4 to 3.1)<sup>d</sup> |
|  |  |  |  |  |  | 2014–2021 | 6.6 (5.6 to 7.7)<sup>d</sup> |  |
|  |  |  |  |  |  | 2021–2024 | −4.1 (−7.1 to −1.0)<sup>d</sup> |  |

Abbreviations: AAPC, average annual percentage change (2000–2024); APC, annual percentage change.
<sup>a</sup> Rates are crude, per 100 000 resident population; n = 25 years per cause. Self-injury mortality (SIM) = suicide + 0.80 × unintentional + 0.90 × undetermined alcohol/other drug poisoning (ages ≥15 years).
<sup>b</sup> Mann–Kendall test (2-sided, tie-corrected). T-S indicates the Theil–Sen slope (per 100 000/y).
<sup>c</sup> Joinpoint regression. Ordinary least-squares linear trends were consistent: SIM, 1.02/y (R² = 0.91); total SIM/homicide, 1.06/y (R² = 0.87); homicide, 0.03/y (not significant).
<sup>d</sup> *p<0.05.*
Data source: Centers for Disease Control and Prevention WONDER underlying cause-of-death files

**Figure 1.**
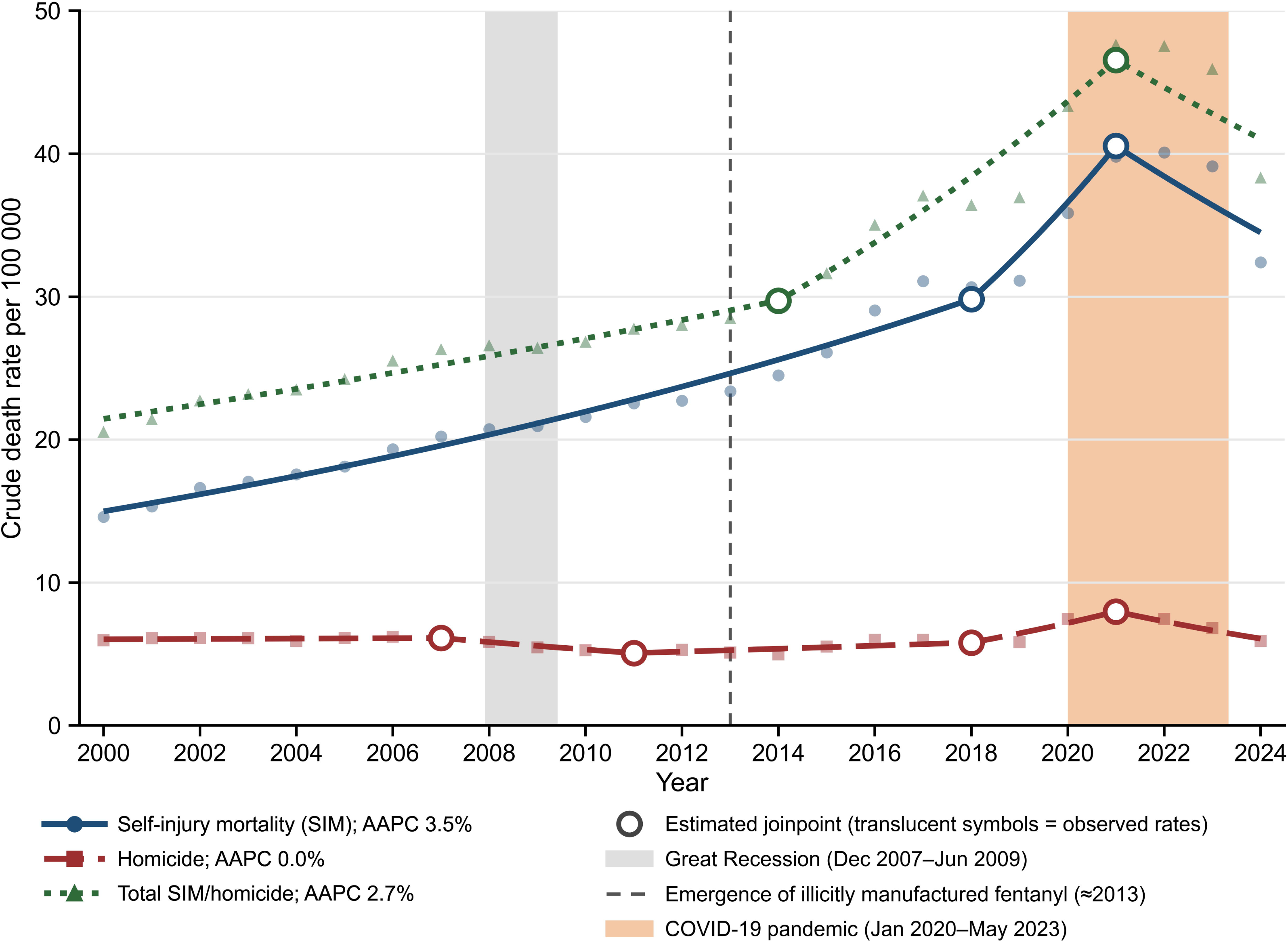
Crude SIM, homicide, and total SIM/homicide rates and joinpoint-fitted trends, United States, 2000–2024. Crude death rates per 100 000. SIM = self-injury mortality (suicide (International Statistical Classification of Diseases, Tenth Revision [ICD-10] codes X60–X84 and Y87.0; all ages), 0.80 × unintentional drug poisoning (X40–X45; ages ≥15 years), and 0.90 × undetermined-intent drug poisoning (Y10–Y15; ages ≥15 years). Trends were fitted by joinpoint regression; open circles mark estimated joinpoints and translucent symbols the observed annual rates. AAPC indicates average annual percentage change over 2000–2024; segment-specific annual percentage changes (APCs) are given in Table 1. Shaded bands indicate the Great Recession (December 2007–June 2009) and the COVID-19 pandemic (January 2020–May 2023); the vertical dashed line indicates the emergence of illicitly manufactured fentanyl (≈2013). Data source: Centers for Disease Control and Prevention WONDER underlying cause-of-death files.

The SIM rate rose from 14.6 deaths per 100 000 population in 2000 to a peak of 40.1 in 2022, before declining to 32.4 in 2024 (τ=0.95; p<0.001; Theil–Sen slope +0.90 deaths per 100 000 per year). The rate increased 3.9% annually through 2017, including during the Great Recession and the period of increasing illicitly manufactured fentanyl availability. The rate increased 10.8% annually during 2018–2021, a period spanning the COVID-19 public health emergency, then declined significantly by 5.3% annually through 2024 (AAPC 3.5%; 95% CI 3.2 to 3.9).

The homicide rate showed no significant monotonic trend, beginning at 6.0 and ending at 5.9 per 100 000 (τ=0.03; p=0.87). Joinpoint regression identified 4 change points (2007, 2011, 2018, 2021). Rates were stable through 2007, declined significantly by 4.6% annually through 2011, and then increased moderately by 1.9% annually through 2017. The rate then increased by 11.2% annually, peaking at 7.8 deaths per 100 000 during the COVID-19 pandemic, before declining by 8.7% annually through 2024. These opposing trends yielded an AAPC of 0.0%. SIM and homicide rates demonstrated short-term covariation, despite their divergent long-term trajectories (table 2).

**Table 2.**
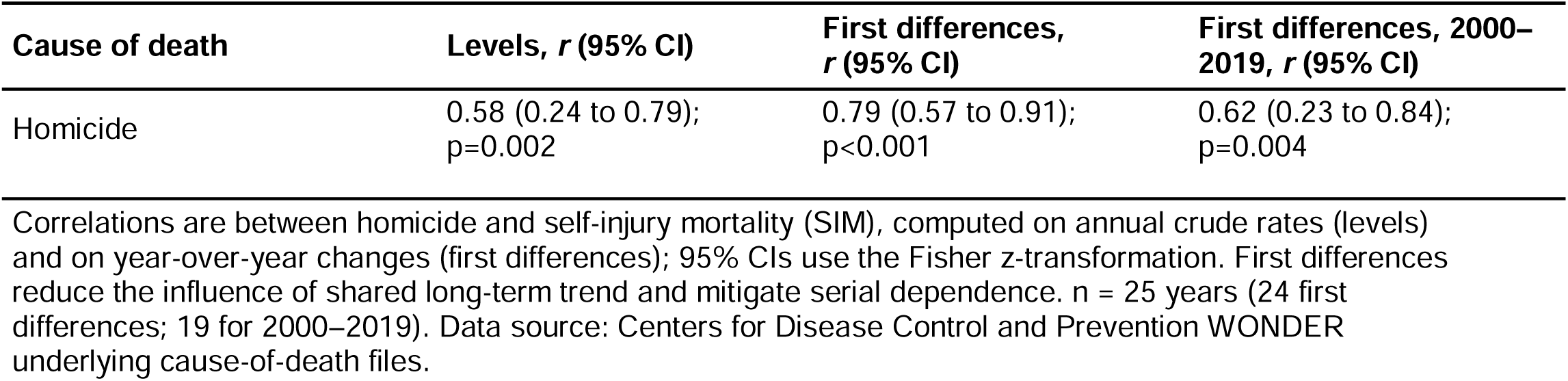
Pearson correlations of homicide with self-injury mortality (SIM), United States, 2000–2024.

Combined self-injury and homicide deaths increased from 20.6 per 100 000 population in 2000 to a peak of 47.6 in 2021, declining to 38.3 in 2024 (τ=0.93; p<0.001; Theil-Sen slope of +0.89 per year). The rate increased by 2.4% annually from 2000, then by 6.6% annually from 2014, and declined by 4.1% annually after 2021. The overall AAPC was 2.7% (95% CI 2.4 to 3.1).

### Geographic patterns

The combined average annual self-injury/homicide mortality rate rose in every state and BEA region between 1999–2001 and 2022–2024 (figure 2). Nationally, it increased from 20.9 to 43.9 per 100 000, a 110.5% increase. Population-weighted regional rates rose from 16.6-23.6 per 100 000 to 39.2-49.4 per 100 000, with the Southeast having the highest rate in both periods. Relative increases were largest in New England (143.7%) and the Great Lakes (128.1%) and smallest in the Southwest (78.6%). In 2022–2024, state rates ranged from 25.2 per 100 000 in Nebraska to 82.2 per 100 000 in the District of Columbia, and relative increases ranged from 56.7% in Nebraska to 228.0% in Maine. West Virginia ranked among the highest in mortality rate (76.8 per 100 000) and relative increase (+226.8%).

**Figure 2.**
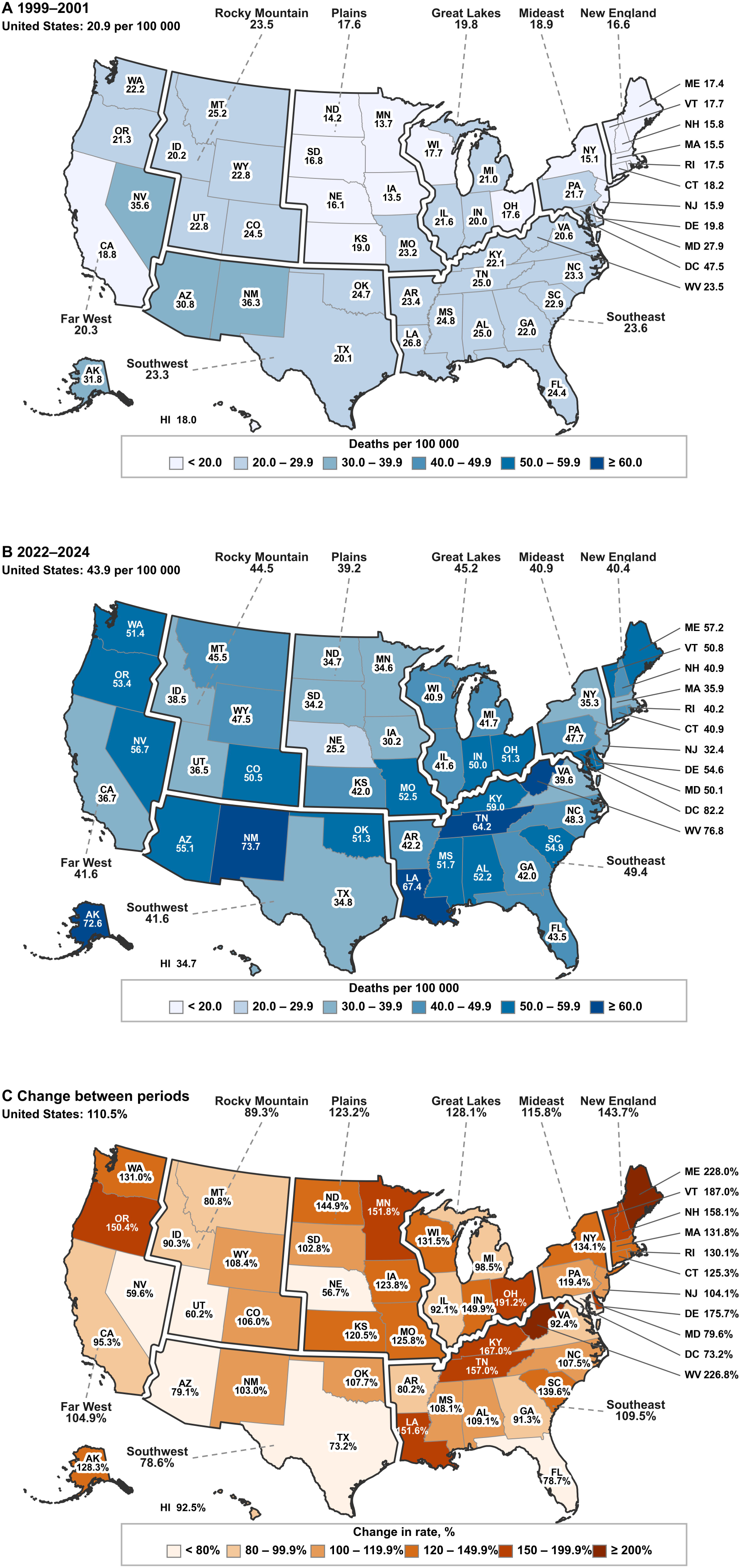
Total SIM/homicide rate by state and region, United States, 1999–2001 and 2022–2024. A. Crude total SIM/homicide rate, 1999–2001; SIM = self-injury mortality (suicide [International Statistical Classification of Diseases, Tenth Revision (ICD-10) codes X60–X84, Y87.0; all ages] + 0.80 × unintentional [X40–X45] and 0.90 × undetermined-intent [Y10–Y15] drug poisoning deaths at ages ≥15 years); homicide = (X85–Y09, Y87.1; all ages, excluding terrorism); total = SIM + homicide. B. Crude total SIM/homicide rate, 2022–2024. C. Percentage change in the total rate from 1999–2001 to 2022–2024. Rates are deaths per 100 000 resident population, pooled over each 3-year period. White gaps separate the 8 US Bureau of Economic Analysis regions; regional and national values are population weighted. Values are grouped into fixed class intervals (key) that are identical in panels A and B. States are identified by US Postal Service abbreviations; DC indicates District of Columbia. Alaska and Hawaii are shown as insets and are not to scale. Data source: Centers for Disease Control and Prevention WONDER underlying cause-of-death files.

The SIM share of combined self-injury and homicide mortality increased nationally from 71.1% to 84.7% (figure 3), rising in every state except South Dakota (−1.6%) and in every region. Although the Great Lakes, Southeast, and Southwest each had homicide shares approaching one-third in 1999–2001, the SIM share exceeded 80% in every region by 2022–2024. The largest relative increase in the SIM share was in the Mideast (24.5%), and the smallest was in the Rocky Mountain region (5.4%). SIM accounted for at least 90% of combined SIM/homicide in New England and the Rocky Mountain region. Mississippi (36.6%) and the District of Columbia (34.7%) retained the largest homicide shares, and the Southeast had the highest regional share (18.3%).

**Figure 3.**
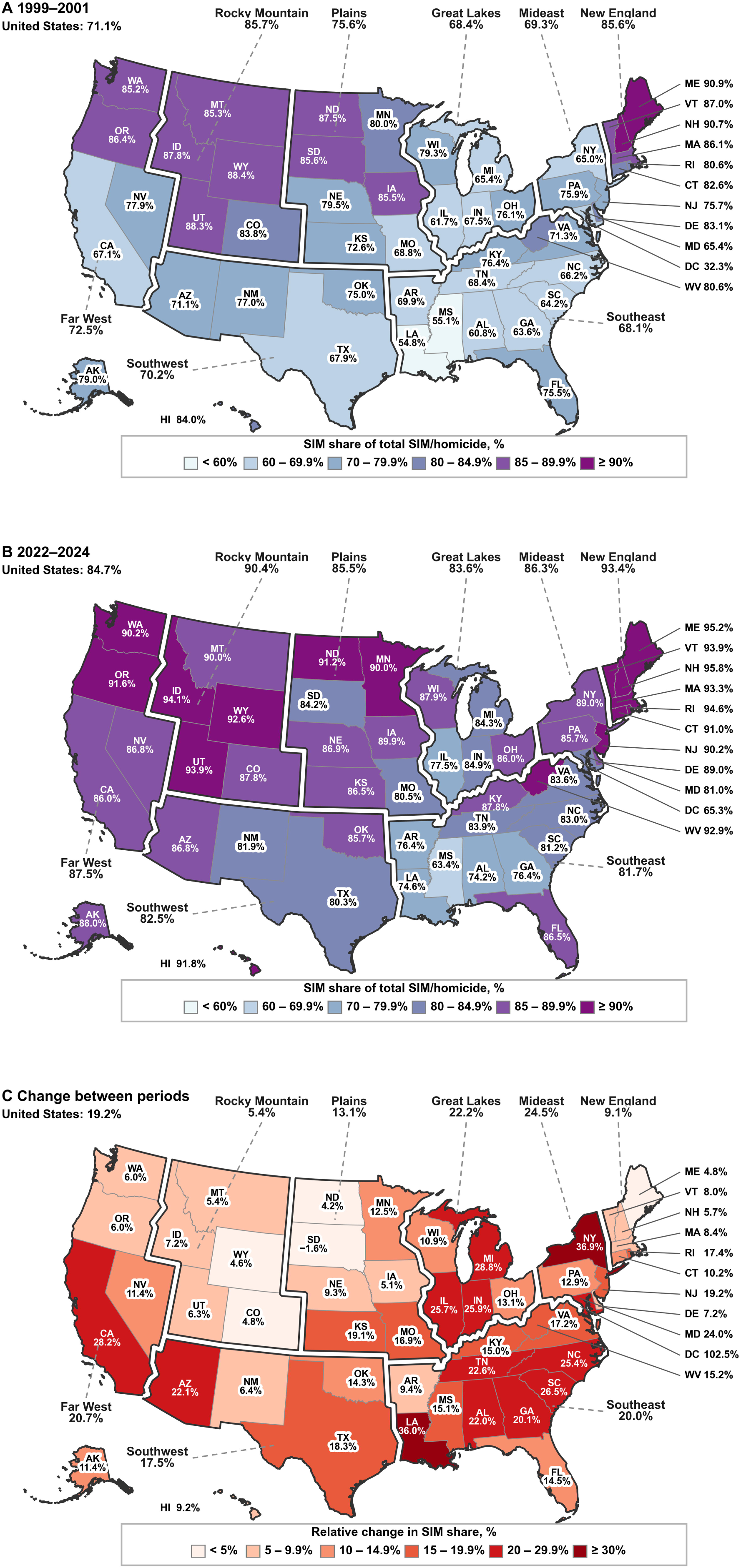
SIM share of total SIM/homicide by state and region, United States, 1999–2001 and 2022–2024. A. SIM as a percentage of total SIM/homicide, 1999–2001. B. The same percentage, 2022– 2024. C. Relative percentage change in that percentage from 1999–2001 to 2022–2024. Definitions of SIM and homicide, regions, class intervals, state abbreviations, and insets are as in Figure 2. Data source: Centers for Disease Control and Prevention WONDER underlying cause-of-death files.

### Sensitivity analyses

In sensitivity analyses, results using attribution weights of 0.70 and 0.80 for unintentional and undetermined drug-poisoning deaths, respectively, were materially unchanged. All change points, significance patterns, and state and regional rankings were identical, and combined self-injury and homicide mortality increased by 102.1%. With weights of 0.60 and 0.70, increases remained universal across all states and regions, and the national SIM share rose from 69.5% to 82.4%. The national self-injury and homicide mortality rate rose 93.3%, nearly doubling, and the first SIM change point shifted from 2018 to 2014, indicating that the acceleration onset was sensitive to the attribution weights. The 2021 change point was consistent across all specifications. Increasing national SIM coincided with a similar increase in unintentional drug poisoning mortality, while suicide rose more moderately (figure 4; online supplemental results and tables 1 and 2).

**Figure 4.**
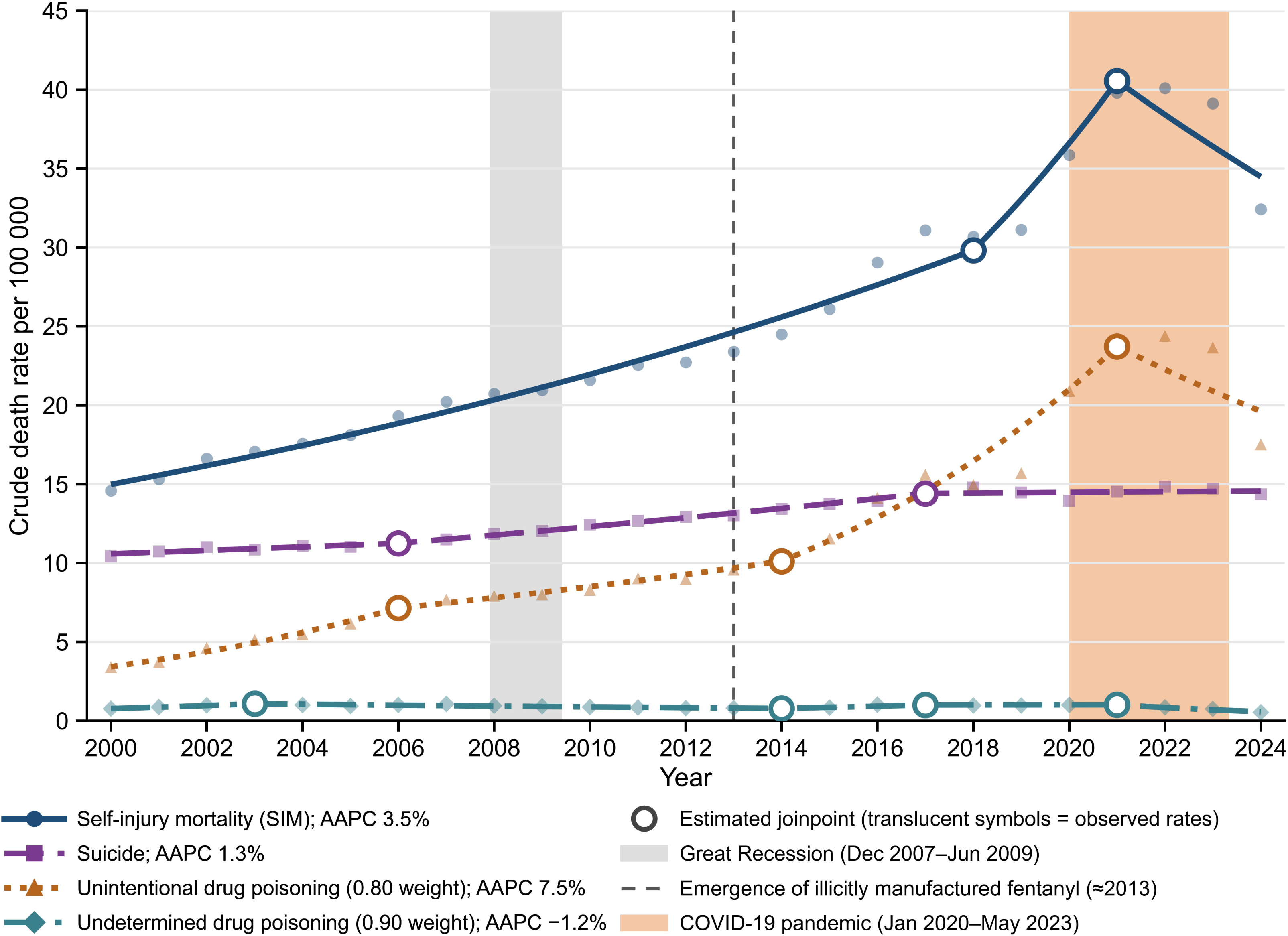
Self-injury mortality (SIM) and its components: crude mortality rates and joinpoint-fitted trends, United States, 2000–2024. Crude death rates per 100 000 resident population. Self-injury mortality (SIM) is the sum of the 3 components plotted: suicide (International Statistical Classification of Diseases, Tenth Revision [ICD-10] codes X60–X84 and Y87.0; all ages), 0.80 × unintentional drug poisoning (X40–X45; ages ≥15 years), and 0.90 × undetermined-intent drug poisoning (Y10–Y15; ages ≥15 years). Trend fitting, symbols, and event markers are as in Figure 1. AAPC indicates average annual percentage change over 2000–2024. Segment-specific annual percentage changes (APCs) are reported in table 1 and online supplemental table 1. Data source: Centers for Disease Control and Prevention WONDER underlying cause-of-death files.

## Discussion

The combined self-injury and homicide mortality rate more than doubled between 1999-2001 and 2022-2024. This increase was overwhelmingly attributable to SIM, which accelerated in 2018–2021, while homicide demonstrated no net long-term trend despite a pronounced, but transient increase during the COVID-19 pandemic. The increase in SIM was accompanied by a shift in the composition of combined mortality towards self-injury, with SIM accounting for 84.7% of the combined burden by 2022–2024, compared with 71.1% in 1999-2001.

The temporal patterns differed among the cause groups. The Great Recession coincided with a decline in homicide, while SIM and combined SIM/homicide rates continued to rise. The emergence and expansion of illicitly manufactured fentanyl coincided with changes in the trajectory of combined mortality. During the COVID-19 period, all 3 mortality categories showed substantial trajectory shifts, with increases peaking in 2021, followed by declines through 2024. Correlations between year-over-year changes in SIM and homicide persisted before the pandemic, indicating short-term temporal covariation despite divergent long-term trajectories. These associations cannot establish causation but suggest that population-level conditions may influence distinct forms of lethal injury on overlapping time scales.

The SIM framework offers a complementary approach to characterising fatal self-injury beyond deaths officially classified as suicide.^8,13^ Medicolegal determination of intent remains essential for suicide surveillance, but conventional suicide counts do not include poisoning deaths classified as unintentional or undetermined. SIM incorporates prespecified population-level attribution weights for a proportion of these deaths, recognising that conventional manner-of-death classifications do not fully capture the potential burden of self-injury deaths. SIM is not intended to establish intent in individual cases or to reclassify a specific proportion of overdose deaths as suicides. Instead, it provides a supplementary surveillance measure that may capture self-injurious mortality otherwise omitted from estimates based on registered suicides.

The contrasting trajectories raise questions about differences in the systems that address SIM and homicide. Inflation-adjusted US government expenditures on criminal justice increased substantially more than state mental health agency expenditures over the study period.^17,18^ Although these expenditure trends do not establish whether differences in investment contributed to the observed mortality patterns, they raise questions about the adequacy of behavioural health resources relative to the growing burden of suicide and drug-related mortality. This is concerning given the heavy toll of suicide and drug-related deaths in midlife.^13,19^

While the present analysis cannot determine whether specific policies contributed to these trajectories, these differences provide context for considering whether investments in prevention adequately address the changing composition of this premature mortality. Suicide, overdose, and homicide require coordinated responses across behavioural health, addiction treatment, emergency care, and other health care services, in addition to criminal justice and law enforcement measures. Prevention strategies should recognise the substantial overlap between suicide risk and substance-related mortality rather than approaching these outcomes exclusively through separate clinical and administrative systems. Upstream prevention efforts also plausibly depend on broader social initiatives that affect education, employment, and access to the social safety net.^20^

The substantial contribution of drug poisoning to self-harm mortality suggests that suicide and overdose prevention should not be treated as separate clinical domains. Patients presenting following nonfatal overdose or other self-injury may have overlapping risks involving suicidal behaviour, substance use, recurrent self-injury, access to lethal means including firearms, and untreated psychiatric illness. Simultaneously, patients identified through suicide prevention efforts may have substantial substance-related risk requiring clinical attention.^21,22^ These overlapping risks support integrated clinical pathways connecting emergency, primary, psychiatric, and addiction care, with assessment and treatment extending beyond the immediate presenting diagnosis.^23^

Suicide and drug-related fatalities may also share population-level risk factors. Family turmoil, fraught relationships, employment challenges, financial distress, insecure housing, legal problems, access to lethal means, substance misuse, mental and medical comorbidities, and inconsistent engagement in healthcare systems are common in both.^24,25^ These shared vulnerabilities suggest opportunities for upstream prevention that address the social and clinical circumstances contributing to both suicidal behaviour and substance misuse. Such efforts are analogous to population-level heart disease and cancer prevention initiatives that reduce the incidence of potentially fatal or disabling conditions.^26,27^

### Limitations

This study has several limitations. First, mortality rates were crude and may partly reflect temporal changes in population age and other demographic characteristics. Second, the ecological design precludes individual-level inference, including inferences about the intent underlying any given drug poisoning death. Third, SIM relies on fixed weights (0.80 and 0.90) for unintentional and undetermined drug poisoning, respectively. Sensitivity analyses using lower weights attenuated the magnitude of the increases without altering the direction or statistical significance of the principal findings. Classification practices vary among jurisdictions, particularly for undetermined-intent deaths (e.g., Maryland),^28–30^ as does toxicologic testing across jurisdictions and manners of death.^31,32^ Cell suppression and small counts also introduce uncertainty into some state comparisons, including Maine’s narrow lead over West Virginia and South Dakota’s decline in SIM share. Fourth, the transition from bridged-race (1999–2001) to single-race (2022–2024) population denominators may have minimally affected the results.

Fifth, excluding September 11, 2001, terrorism deaths means that homicide does not capture all other-directed fatal injury; including them would markedly reduce the combined SIM/homicide increase in New York (from 134.1% to 94.1%) and New Jersey (from 104.1% to 74.1%). Sixth, the estimated change points and their temporal correspondence to the Great Recession, fentanyl emergence, and the COVID-19 pandemic are descriptive, not causal. Seventh, mortality trends reflect the combined influence of the frequency of drug self-intoxication and the probability that such events are lethal. As illicitly manufactured fentanyl displaced heroin and prescription opioids, differences in per-event lethality may have contributed to increases in drug-poisoning mortality independently of changes in the frequency of self-injurious behaviour.^33,34^ Consequently, the 2018–2021 acceleration may overstate the growth in SIM, while expanded access to naloxone and adoption of Good Samaritan laws may have contributed to the post-2021 decline independently of changes in behaviour. Differences in the timing of regional fentanyl penetration may similarly contribute to geographic differences in mortality increases.

Finally, SIM is an indirect, pragmatic measure and does not capture every death that might fall within a broader conceptual definition of fatal self-injury. For example, some deaths involving impaired or speeding driving may be relevant to such a framework.^8,13^

Strengths include a 25-year national mortality series, complementary temporal and geographic analyses, and use of SIM to examine a broader burden of fatal self-injury than suicide counts alone.^8,9^ The consistency of the temporal and geographic findings reinforces that SIM accounts for an increasing share of combined self-injury and homicide mortality in the United States.

## Conclusions

From 2000 through 2024, US combined mortality from self-injury and homicide increased substantially and became increasingly dominated by suicide and drug poisoning. This pattern reflects a growing burden of fatal self-injury within a broader national public health crisis that predates the COVID-19 pandemic.^35^ Future research should prioritise advancing measurement of SIM. Better linkage between existing data systems, including a self-injury indicator on death certificates that is independent of suicide, unintentional, and undetermined manners of death, could lessen reliance on indirect attribution.^36^ Linking mortality records with emergency department visits, toxicology reports, psychiatric and substance-use treatment records, past self-harm incidents, and other longitudinal data could support individual-level investigations of pathways that currently can be examined only through population mortality data. Such research could also clarify the extent to which poisoning deaths classified as unintentional or undetermined share antecedent characteristics with established deaths by suicide.

These findings support evaluating integrated prevention strategies that address suicide prevention, overdose prevention, and substance-use care while maintaining geographically responsive approaches to homicide prevention. Recognising the substantial contribution of fatal self-injury to premature mortality could help align psychiatric, addiction, emergency, and public health services with the changing composition of lethal injury.

## Acknowledgements

We used Claude (Anthropic; Opus 4.8, Fable 5, Opus 5, Fable 5.1, and Opus 5.5 models; July–October 2026) to write the code and help prepare workbooks, tables, and figures (online supplemental methods). Claude played no role in conceiving and designing the study or interpreting the results. HJ independently verified all statistical formulae and values and corrected output in table 1. IRHR verified the derived rates against the source, CDC WONDER. The authors used Claude (Anthropic PBC; claude.ai web application and Claude Code desktop application) for editorial assistance with the manuscript: Claude Opus 4.8 (August 2–3, 2026 and December 9, 2026) in formatting figure notes, page layout, and sections, and Claude Opus 5 (August 18, 2026) in helping simplify dense reporting of increasing SIM/homicide rates.

## Contributors

IRHR conceived and designed the study. IRHR, MO, HJ, EDC, and TRM acquired, analysed, or interpreted the data. IRHR, MO, HJ, EDC, AB, and TRM drafted the manuscript. All authors (IRHR, MO, AB, EDC, TRM, HSC, SS, KBN, JP and HJ) critically reviewed the manuscript for important intellectual content and approved the final version. HJ and IRHR performed the statistical analysis. IRHR and HJ had full access to all the data in the study and take responsibility for the integrity of the data and the accuracy of the data analysis. IRHR is the guarantor. The authors used Claude (Anthropic) for coding, figure and workbook preparation, and editorial assistance (see Acknowledgements); they reviewed all output and take full responsibility for the content.

## Patient consent for publication

Not applicable.

## Ethics approval

This study used publicly available, aggregated, de-identified mortality data and was exempt from review under the Common Rule (45 CFR 46).

## Provenance and peer review

Not commissioned; externally peer reviewed.

## Data availability statement

Data are available in a public, open access repository. The mortality data analysed in this study are publicly available from CDC WONDER (https://wonder.cdc.gov/). The statistical code and workbooks used in the analyses are available from the corresponding author upon approval of a proposal.

## Supplemental material

This content has been supplied by the authors. It includes online supplemental methods, results, tables 1 and 2, and the STROBE checklist (online supplemental table 3).

