## Supplemental Material for "Twenty-first century trends and patterns of self-injury mortality and homicide in the United States"

This supplementary material has been provided by the authors to give readers additional information about their work.

**Supplementary methods. Use of Claude (Anthropic) Large Language Models in the Analyses**

**Platform.** Claude (Anthropic PBC, San Francisco, California) was accessed through the claude.ai web application (chat and Cowork) and the Claude Code desktop application.

**Models and tasks.** Claude Opus 4.8 (July 28–August 3, 2026) compiled the CDC WONDER extracts into the study workbooks, prepared the Table 1 scaffold, and wrote and ran the code for the temporal and geographic analyses and for early drafts of the trend charts. All code was written in Python (NumPy, SciPy, GeoPandas). Claude Fable 5 (August 7, 2026) performed the Pearson correlation analyses with Fisher z-transformed 95% CIs (table 2 in the main text and Supplementary table 2). The maps in Figures 2 and 3 were prepared by a co-author (A.B.). Claude Fable 5.1 (September 12, 2026) revised their state and regional labels and (October 2–13, 2026) reconstructed the analysis code. Claude Opus 5.5 (September 23, 2026) refit the joinpoint models from the study workbook to build Figures 1 and 4. On October 25, 2026, it enhanced the maps in Figures 2 and 3: it redrew them as vector graphics from the study workbook, keeping the coauthor’s design and data classes, removed hue/colour bleeding around state labels, repositioned overlapping labels, and separated the BEA regions with white gaps. It also corrected figure legends and revised the figure files (October 22–30, 2026). The authors verified Claude’s work.

**Supplementary table 1.** Trends in crude mortality rates for SIM and its components, United States, 2000–2024

**Supplementary table 2.** Pearson correlations of each component with SIM, United States, 2000–2024

**Supplementary table 3.** STROBE Statement—Checklist of items that should be included in reports of observational studies

**Supplementary results. Covariation of SIM and homicide**

The raw annual rate series (levels) for self-injury mortality (SIM) and homicide were moderately correlated (r = 0.58; p=0.002; table 2 in the main text). The association was stronger for year-over-year changes (r = 0.79; p<0.001), reducing the influence of a shared long-term trend. It persisted when the analysis was restricted to the pre-pandemic years 2000–2019 (r = 0.62; p=0.004). Thus, the short-term synchrony was not solely an artifact of the COVID-19 surge and subsequent decline. These correlations are descriptive but consistent with population-level conditions that influence SIM and homicide on overlapping time scales.

**Supplementary results. Components of self-injury mortality**

Figure 4 in the main text displays 2000–2024 trend rates for SIM and its three disaggregated components: registered suicides at all ages, and 0.8 and 0.9 of unintentional and undetermined drug poisoning deaths at ages 15 years and older, respectively. Trends for the SIM components

differed markedly in their level, trajectory, and volatility. The main text describes the overall trends.

The suicide rate increased overall, from 10.4 per 100 000 in 2000 to a peak of 14.8 in 2022, then declined to 14.4 in 2024. With a lower base, the weighted unintentional drug poisoning death rate rose more than 7-fold from 3.4 per 100 000 to a peak of 24.4 in 2022, before declining to 17.5 in 2024. The weighted undetermined drug poisoning mortality essentially plateaued at a low level, ranging from 0.6 to 1.1 per 100 000. Mann-Kendall tests confirmed significant monotonic increases for SIM and suicide and its unintentional drug poisoning component (Supplementary table 1). No monotonic trend manifested in the undetermined drug poisoning death rate.

Joinpoint regression showed that both drug poisoning components, but not suicide, shared the SIM rate’s 2021 inflection; no component had a joinpoint at SIM’s 2018 inflection. The suicide component plateaued after 2017, with no pandemic-era inflection, as SIM accelerated. Both drug poisoning components shared joinpoints, aligning first with the onset of illicit fentanyl, then with the pandemic and its waning. The undetermined drug poisoning death rate fell by 17% annually in the post-pandemic years.

Unintentional drug poisoning mortality dominated SIM’s growth and change throughout the observation period. It accounted for 79.2% of the net increase in SIM between 2000 and 2024, and the respective shares of suicide and undetermined drug poisoning were 22.0% and −1.2%. Between 2021 and 2024, unintentional drug poisoning accounted for 91.4% of the decline in SIM. Suicide’s share of SIM was 71.5% in 2000 and 44.3% in 2024. In 2022, it was 37%. The weighted unintentional drug poisoning death rate exceeded the suicide rate in 2016. This excess persisted, and the ratio peaked in 2021, when the weighted unintentional drug poisoning death rate was 1.67 times the suicide rate.

**Supplementary table 1. Trends in crude mortality rates for SIM and its components, United States, 2000–2024a**

| **Cause of death** | **Crude rate per 100 000** | | **Overall monotonic trend^b^** | | | **Joinpoint regression^c^** | | |
| --- | --- | --- | --- | --- | --- | --- | --- | --- |
|  | **2000** | **2024** | **Kendall’s**  **Tau** | ***P value*** | **T-S slope (95% CI)** | **Trend period** | **APC, % (95% CI)** | **AAPC, % (95% CI)** |
| Self-injury mortality (SIM) | 14.6 | 32.4 | 0.95 | <0.001 | 0.90 (0.75 to 1.09) | 2000–2018 | 3.9 (3.5 to 4.3)^d^ | 3.5 (3.2 to 3.9)^d^ |
|  |  |  |  |  |  | 2018–2021 | 10.8 (8.0 to 13.6)^d^ |  |
|  |  |  |  |  |  | 2021–2024 | −5.3 (−8.5 to −1.9)^d^ |  |
| Suicide | 10.4 | 14.4 | 0.89 | <0.001 | 0.21 (0.19 to 0.24) | 2000–2006 | 1.0 (0.6 to 1.5)^d^ | 1.3 (1.2 to 1.5)^d^ |
|  |  |  |  |  |  | 2006–2017 | 2.3 (2.1 to 2.5)^d^ |  |
|  |  |  |  |  |  | 2017–2024 | 0.2 (−0.2 to 0.5) |  |
| Unintentional drug poisoning (0.80 weight) | 3.4 | 17.5 | 0.95 | <0.001 | 0.68 (0.59 to 0.88) | 2000–2006 | 13.0 (10.5 to 15.6)^d^ | 7.5 (6.8 to 8.2)^d^ |
|  |  |  |  |  |  | 2006–2014 | 4.4 (2.9 to 6.0)^d^ |  |
|  |  |  |  |  |  | 2014–2021 | 12.9 (10.9 to 15.0)^d^ |  |
|  |  |  |  |  |  | 2021–2024 | −6.1 (−11.0 to −1.0)^d^ |  |
| Undetermined drug poisoning (0.90 weight) | 0.8 | 0.6 | −0.12 | 0.40 | −0.004 (−0.014 to 0.002) | 2000–2003 | 11.5 (7.6 to 15.6)^d^ | −1.2 (−1.7 to −0.7)^d^ |
|  |  |  |  |  |  | 2003–2014 | −2.8 (−3.6 to −2.0)^d^ |  |
|  |  |  |  |  |  | 2014–2017 | 8.6 (5.2 to 12.0)^d^ |  |
|  |  |  |  |  |  | 2017–2021 | 0.3 (−2.5 to 3.1) |  |
|  |  |  |  |  |  | 2021–2024 | −17.0 (−20.3 to −13.5)^d^ |  |

Abbreviations: AAPC, average annual percentage change (2000–2024); APC, annual percentage change; SIM, self-injury mortality, defined as suicide (*International Statistical Classification of Diseases, Tenth Revision* [ICD-10] codes X60–X84, Y87.0; all ages) + 0.80 × unintentional drug poisoning (X40–X45; ages ≥15 years) + 0.90 × undetermined-intent drug poisoning (Y10–Y15; ages ≥15 years).

^a^ Rates are crude, per 100 000 resident population; n = 25 years per component. SIM components may not sum to total SIM exactly because of rounding.

^b^ Mann–Kendall test (2-sided, tie-corrected). T-S indicates the Theil–Sen slope (per 100 000/y).

^c^ Joinpoint regression: piecewise log-linear model of ln(rate) on year; joinpoints selected by the Bayesian information criterion (≥4 observations per segment; ≤4 joinpoints).

^d^ p<0.05.

Data source: Centers for Disease Control and Prevention WONDER underlying cause-of-death files.

Year-over-year changes in SIM and its weighted unintentional drug poisoning component showed an almost perfect correlation (r = 0.99; p<0.001) (Supplementary table 2). SIM correlated moderately with the undetermined component, but there was no significant correlation with suicide. Whereas changes in the two drug poisoning components moved in tandem, they were independent of changes in suicide. Consequently, year-to-year changes in SIM are almost exclusively driven by unintentional drug poisoning mortality.

**Supplementary table 2. Pearson correlations of each component with SIM, United States, 2000–2024**

| **Component** | **Levels, *r* (95% CI)** | **First differences,**  ***r* (95% CI)** | **First differences,**  **2000–2019, *r* (95% CI)** |
| --- | --- | --- | --- |
| Suicide | 0.93 (0.84 to 0.97); p<0.001 | 0.28 (−0.14 to 0.61); p=0.18 | 0.25 (−0.23 to 0.63); p=0.30 |
| Unintentional drug poisoning (0.80 weight) | 0.997 (0.992 to 0.998); p<0.001 | 0.99 (0.98 to 0.996); p<0.001 | 0.96 (0.90 to 0.99); p<0.001 |
| Undetermined-intent drug poisoning (0.90 weight) | −0.14 (−0.50 to 0.27); p=0.52 | 0.62 (0.29 to 0.82); p=0.001 | 0.62 (0.23 to 0.84); p=0.005 |

Correlations are between each component and total SIM. Methods and sample sizes are the same as for table 2 in the main text. Data source: Centers for Disease Control and Prevention WONDER underlying cause-of-death files.

Disaggregation of SIM revealed divergence between this mortality and suicide across the observation period. If surveillance of fatal self-injury were confined to registered suicides, then both its magnitude and its recent reversal would have been missed. Since unintentional drug poisoning mortality dominates SIM’s trajectory, the operationalisation of the latter mortality should be interpreted as a population-attributable measure, not a basis for estimating misclassified suicides. Sensitivity analyses to the attributed weights of 0.8 and 0.9 in the unintentional and undetermined components of SIM are reported in the main text.

**Supplementary table 3. STROBE Statement—Checklist of items that should be included in reports of observational studies**

**Manuscript title:** Rockett IRH, et al. Twenty-first century trends and patterns of self-injury mortality and homicide in the United States. Injury Prevention.

| **Section/Topic** | **Item No** | **Recommendation** | **Location in manuscript** |
| --- | --- | --- | --- |
| Title and abstract | 1 | (a) Indicate the study’s design with a commonly used term in the title or the abstract  (b) Provide in the abstract an informative and balanced summary of what was done and what was found | (a) Abstract (Methods)  (b) Abstract |
| **Introduction** | | | |
| Background/rationale | 2 | Explain the scientific background and rationale for the investigation being reported | Background, paragraphs 1–4 |
| Objectives | 3 | State specific objectives, including any prespecified hypotheses | Background, final paragraph |
| **Methods** | | | |
| Study design | 4 | Present key elements of study design early in the paper | Methods, first paragraph |
| Setting | 5 | Describe the setting, locations, and relevant dates, including periods of recruitment, exposure, follow-up, and data collection | Methods: Data source and conceptual measurement |
| Participants | 6 | *Cross-sectional study*—Give the eligibility criteria, and the sources and methods of selection of participants | Methods: Data source and conceptual measurement |
| Variables | 7 | Clearly define all outcomes, exposures, predictors, potential confounders, and effect modifiers. Give diagnostic criteria, if applicable | Methods: Data source and conceptual measurement |
| Data sources/ measurement | 8* | For each variable of interest, give sources of data and details of methods of assessment (measurement). Describe comparability of assessment methods if there is more than one group | Methods: Data source and conceptual measurement |
| Bias | 9 | Describe any efforts to address potential sources of bias | Methods: Statistical analysis (suppressed cells; sensitivity analyses) |
| Study size | 10 | Explain how the study size was arrived at | Methods: Data source and conceptual measurement |
| Quantitative variables | 11 | Explain how quantitative variables were handled in the analyses. If applicable, describe which groupings were chosen and why | Methods: Data source and conceptual measurement; Statistical analysis |
| Statistical methods | 12 | (a) Describe all statistical methods, including those used to control for confounding  (b) Describe any methods used to examine subgroups and interactions  (c) Explain how missing data were addressed  *Cross-sectional study*—If applicable, describe analytical methods taking account of sampling strategy  (e) Describe any sensitivity analyses | (a) Methods: Statistical analysis  (c) Methods: Statistical analysis (suppressed cells)  (e) Methods: Statistical analysis (sensitivity analyses) |

| **Results** | | | |
| --- | --- | --- | --- |
| Participants | 13* | (a) Report numbers of individuals at each stage of study—eg numbers potentially eligible, examined for eligibility, confirmed eligible, included in the study, completing follow-up, and analyzed  (b) Give reasons for non-participation at each stage  (c) Consider use of a flow diagram | Not applicable (aggregated population mortality data) |
| Descriptive data | 14* | (a) Give characteristics of study participants (eg demographic, clinical, social) and information on exposures and potential confounders  (b) Indicate number of participants with missing data for each variable of interest | (a) Methods: Data source and conceptual measurement; Results |
| Outcome data | 15* | *Cross-sectional study*—Report numbers of outcome events or summary measures | Results; tables 1 and 2; figures 1–4 |
| Main results | 16 | (a) Give unadjusted estimates and, if applicable, confounder-adjusted estimates and their precision (eg, 95% confidence interval). Make clear which confounders were adjusted for and why they were included  (b) Report category boundaries when continuous variables were categorized  (c) If relevant, consider translating estimates of relative risk into absolute risk for a meaningful time period | (a) Results; tables 1 and 2  (b) Figures 2 and 3 (class intervals) |
| Other analyses | 17 | Report other analyses done—e.g., analyses of subgroups and interactions, and sensitivity analyses | Results: Sensitivity analyses; table 2; online supplemental tables 1 and 2 |
| **Discussion** | | | |
| Key results | 18 | Summarize key results with reference to study objectives | Discussion, paragraph 1 |
| Limitations | 19 | Discuss limitations of the study, taking into account sources of potential bias or imprecision. Discuss both direction and magnitude of any potential bias | Discussion: Limitations |
| Interpretation | 20 | Give a cautious overall interpretation of results considering objectives, limitations, multiplicity of analyses, results from similar studies, and other relevant evidence | Discussion |
| Generalizability | 21 | Discuss the generalizability (external validity) of the study results | Discussion; Conclusions |
| **Other information** | | | |
| Funding | 22 | Give the source of funding and the role of the funders for the present study and, if applicable, for the original study on which the present article is based | Funding statement |

*Give information separately for cases and controls in case-control studies and, if applicable, for exposed and unexposed groups in cohort and cross-sectional studies.

**Note:** The following Explanation and Elaboration open-access article discusses each checklist item and provides methodological background and published examples of transparent reporting: Dewidar O, Shamseer L, Melendez-Torres GJ, et al. Improving the Reporting on Health Equity in Observational Research (STROBE-Equity): Extension Checklist and Elaboration. *JAMA Netw Open*. 2025;8(9):e2532512. doi: 10.1001/jamanetworkopen.2025.32512.  <https://jamanetwork.com/journals/jamanetworkopen/fullarticle/2838494>
